# Biallelic loss-of-function variants in *FMN1* cause recessive hearing loss in humans and mice

**DOI:** 10.64898/2026.12.07.26369371

**Authors:** Barbara Vona, Chun-Yu Tung, Delphine Dupin-Deguine, Masoome Alerasool, Shelby Redfield, Margaret A Kenna, Ehsan Ghayoor Karimiani, Emma Clement, Diana Johnson, Atiye Eslahi, Luke Mansard, Reza Maroofian, Henry Houlden, Daniel Greene, AURAGEN Consortium, A. Eliot Shearer, Majid Mojarrad, Anne-Françoise Roux, Kathleen Freson, Benjamin J. Perrin, Andrew Mumford, Ernest Turro

## Abstract

We previously showed that loss-of-function variants in *FMN1*, encoding the formin-1 cytoskeletal regulator, are statistically associated with recessive congenital hearing loss. This association was recently corroborated by a case report on a single consanguineous family and a knockout mouse. Here we report six unrelated families with homozygous *FMN1* variants predicted to abolish function: three canonical splice-site variants that cause frameshifts in minigene assays, a frameshift present in two families, and a nonsense variant. Affected individuals have bilateral, moderate sensorineural hearing loss. Two independent frameshift alleles in exon 5 of mouse *Fmn1* cause elevated auditory thresholds with stereocilia bundles present on outer and inner hair cells at 6 weeks. Together with the recent case report, these data definitively establish biallelic *FMN1* loss-of-function as a cause of autosomal recessive non-syndromic hearing loss, extend its allelic spectrum, and show that two additional mouse loss-of-function alleles reproduce the phenotype.

## Introduction

Congenital hearing loss has an estimated worldwide prevalence of 1–3 cases per 1,000 livebirths but varies across geographies due to differences in population background, health, and reproductive practices (1). Because congenital hearing loss has a profound impact on communication and social integration, it represents a major global health burden. Consequently, considerable research has focused on improving diagnosis and developing corrective interventions such as gene therapy (2, 3).

Approximately one quarter of cases of congenital hearing loss are due to an array of environmental hazards such as antenatal infection and exposure to ototoxins in pregnancy (4, 5). The remaining three quarters of cases have a genetic etiology (6, 7) and usually result in isolated hearing loss, although sometimes it is associated with syndromic features affecting other organ systems (6). Genetic hearing loss has been associated with variants in more than 300 genes and remains among the most genetically heterogeneous human traits (8, 9). This diversity reflects the functional and anatomical complexity of the specialist structures required for correct auditory function. Implicated genes include genes encoding transcription factors required for inner ear development, components of neural gap junctions and ion channels required for synaptic transmission, and extracellular matrix proteins. Prominent amongst genes associated with non-syndromic hearing loss are those that encode cytoskeletal components or regulators within the hair cell bundles of the auditory membrane that are responsible for the mechanosensory detection of sound (10, 11).

We previously reported the application of the Bayesian statistical method BeviMed (12) to infer associations between 19,663 protein coding genes and each of 269 rare disease labels assigned to participants in the United Kingdom (UK) 100,000 Genomes Project (100-KGP) (13). In that study, we reported 241 known and 19 candidate genetic associations. These included associations between congenital hearing impairment and recessive loss-of-function variants in two genes: *GPR156*, which we validated in cell and mouse models at that time, and *FMN1*, encoding the cytoskeletal regulator formin 1, which we validate in the current work. The association with *FMN1* arose due to the existence of two pedigrees in which biallelic *FMN1* variants and hearing loss segregated (13). Recently, a homozygous splice-acceptor variant was reported in a single pedigree with hearing loss, supported by observations of hearing loss in a mouse *Fmn1* null model (14).

To further explore the relationship between *FMN1* variants and hearing loss, we performed a detailed analysis of phenotypes in the two pedigrees from the original 100-KGP discovery collection and from a further four pedigrees with loss-of-function *FMN1* variants identified by international collaborators. Using minigene assays and two different mouse models of *Fmn1* gene inactivation, we explored the disease mechanism and validated the association between loss-of-function *FMN1* variants and hearing loss.

## Results

### Clinical genetics and variant identification

Pedigrees A and C were ascertained in the 100-KGP (13). Pedigree B, the only family without parental consanguinity, is from Africa, and was identified through Plan France Médecine Génomique (PFMG). Pedigrees D and F are from the Middle East, and pedigree E is of Asian ancestry (Fig. 1A). Pedigree D is complex, with multiple branches of consanguinity and four cousins with deafness who were unavailable for segregation analysis.

**Figure 1.**
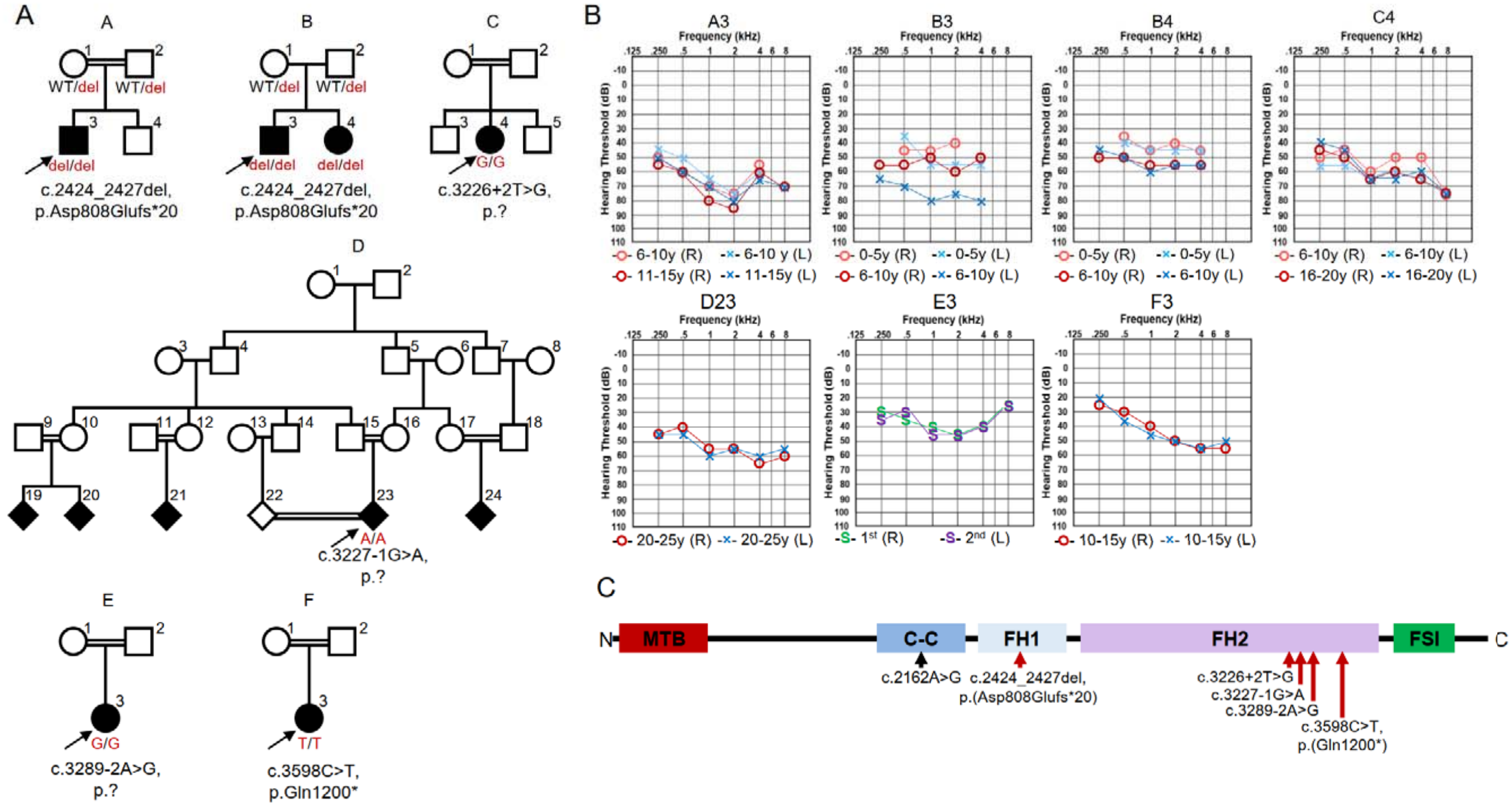
Biallelic *FMN1* variants in six families with hearing loss. (A) Pedigrees of families A to F; an arrow denotes the proband, filled symbols denote affected individuals, double lines indicate consanguinity, and genotypes are shown for tested members (del for deletion). Numbers inside of pedigree symbols represent additional healthy family members. Diamond symbols are used in Pedigree D to conceal identity and showing only key unaffected and affected individuals in the last generation. (B) Audiograms of A3, B3, B4, C4, D23, E3 and F3. Thresholds from the right (R) and left (L) ear are represented in circles and crosses, respectively. S denotes sound-field thresholds that were measured in the first five years of life. (C) FMN1 protein (NP_001264242.1, 1,419 residues) with the microtubule-binding (MTB), coiled-coil (C-C), FH1, FH2 and FSI domains and the variants from this study (red arrows); the c.2162-2A>G variant of Kamal et al. is marked with a black arrow. Splice variants are placed at the affected region.

Audiometry, available for seven individuals from six families, confirmed mild to moderate sensorineural hearing loss (Fig. 1B). Hearing loss was sensorineural, bilateral (slightly asymmetric in B3) and mild to moderate, with a relatively flat (B4, D23, E3) or gently sloping (C4, F3) configuration, or irregular with a localized 4 kHz improvement (A3). It was stable on follow-up and was reported fluctuating in C4. Onset was congenital in A3, B3, B4, C4 and E3. E3 failed newborn screening and was diagnosed by ABR. Hearing loss started at approximately 6-10 years of age for D23 and is described as postlingual, with the exact age not noted for F3.

Pure-tone averages of the better ear were analyzed. A3 had a pure-tone average PTA_0.5-4Hz_ of 62.5 dB and 68.75 dB at the ages of 6-10 and 11-15 years, respectively. This was 45 dB and 53.75 dB in B3 at ages 0-5 and 6-10 years in B3, 41.25 dB and 53.75 dB at 0-5 and 6-10 years in B4, 51.25 dB and 57.50 dB at 6-10 and 16-20 years in C4, 50 dB in D23 at 20-25 years, 40 dB in E3 at both 0-12 and 13-24 months (with otoacoustic emissions present at 3 months), and 43.75 dB in F3 at 10-15 years, all corresponding to moderate hearing loss.

No other clinical features were shared among all affected individuals except for hearing loss (Table 1). No limb anomalies or vestibular dysfunction were reported in affected individuals, in contrast to the limb and renal phenotypes of the recently reported *Fmn1* mutant mice (15). A3 reported a duplicated renal pelvis. Of note, F3 had cystic fibrosis due to a pathogenic *CFTR* homozygous variant (7:117592219del (NM_000492.4:c.2052del, p.Lys684Asnfs*38)). F3 also had poor growth and recurrent respiratory infections, as well as hearing loss attributed to the *FMN1* variant described here. A3, B3, and D23 had light hair at birth. B4 had sparse grey hair. A3, C4, and D23 had malar flattening. B3 and B4 had telecanthus, and C4 had hypertelorism. C4 had congenital hypothyroidism. B3 and B4 had multiple irregularly shaped, variably sized hypopigmented macules and patches with ill-defined borders, forming a mottled and partially confluent pattern over the anterior chest.

**Table 1.**
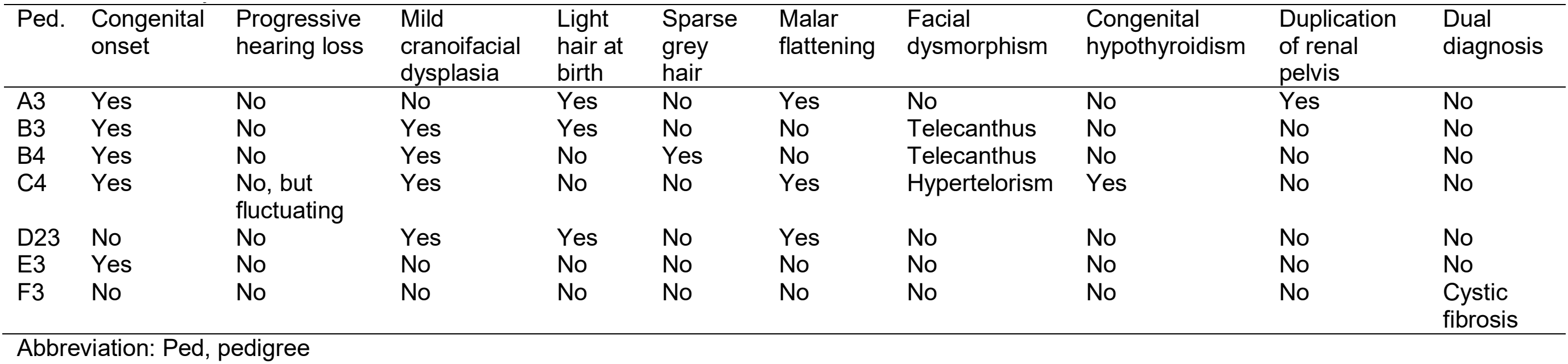
Summary of clinical information.

| Ped. | Congenital onset | Progressive hearing loss | Mild cranoifacial dysplasia | Light hair at birth | Sparse grey hair | Malar flattening | Facial dysmorphism | Congenital hypothyroidism | Duplication of renal pelvis | Dual diagnosis |
|---|---|---|---|---|---|---|---|---|---|---|
| A3 | Yes | No | No | Yes | No | Yes | No | No | Yes | No |
| B3 | Yes | No | Yes | Yes | No | No | Telecanthus | No | No | No |
| B4 | Yes | No | Yes | No | Yes | No | Telecanthus | No | No | No |
| C4 | Yes | No, but fluctuating | Yes | No | No | Yes | Hypertelorism | Yes | No | No |
| D23 | No | No | Yes | Yes | No | Yes | No | No | No | No |
| E3 | Yes | No | No | No | No | No | No | No | No | No |
| F3 | No | No | No | No | No | No | No | No | No | Cystic fibrosis |

Abbreviation: Ped, pedigree

All affected individuals are homozygous for one of five variants in NM_001277313.2 (GRCh38): three canonical splice-site variants (15:32926172 A>C (c.3226+2T>G), 15:32910536 C>T (c.3227-1G>A), 15:32908580 T>C (c.3289-2A>G)), a four-base deletion (15:32969273 CTCTG>C (c.2424_2427del, p.Asp808Glufs*20)), and a nonsense variant (15:32900035 G>A (c.3598C>T, p.Gln1200*)) (Table 2). The variants are absent or rare in gnomAD v4.1.2 (all have a total minor allele frequency < 1/10,000) and are not present in homozygous form. Splice prediction scores of the three canonical splice-site variants are shown in Table S1. Mapped onto the 1,419-residue protein, the 4 bp deletion lies in the FH1 domain, and the remaining four variants fall within the FH2 domain (Fig. 1C).

**Table 2.** *FMN1* variants identified in the present study.

| **P** | **Chr15 Genomic location (GRCh38)** | ***FMN1* c. position** | **FMN1 p. position** | **Zyg** | **AF gnomAD (v.4.1.0)** | **MAF gnomAD (v4.1.0)** | **MAF Pop gnomAD (v4.1.0)** | **AF TOPMed v8** | **All of Us** | **CADD** |
|---|---|---|---|---|---|---|---|---|---|---|
| A, B | g.32969282_32969285del | c.2424_2427del | p.(Asp808Glufs*20) | Hom | 4.0e-5 | 4.1e-4 | African American | 4.0e-5 | 8.4e-5 | 34 |
| C | g.32926172A>C | c.3226+2T>G | p.? | Hom | NP | NP | NP | NP | NP | 32 |
| D | g.32910536C>T | c.3227-1G>A | p.? | Hom | 2.6e-6 | 2.7e-5 | African American | 5.7e-6 | 7.0e-6 | 27.7 |
| E | g.32908580T>C | c.3289-2A>G | p.? | Hom | 5.3e-6 | 1.7e-5 | “Remaining” | NP | 1.0e-5 | 32.0 |
| F | g.32900035G>A | c.3598C>T | p.(Gln1200*) | Hom | 6.3e-7 | 8.5e-7 | European (non-Finnish) | NP | NP | 31.0 |

All variants are annotated according to NC\_000015.10 (genomic, GRCh38) and NM\_001277313.2 (coding DNA). Residue position is according to NP\_001264242.1. Abbreviations: AF, allele frequency; chr, chromosome; MAF, maximum allele frequency; NP, not present; P, pedigree; Pop, population; Zyg, zygosity.

### Characterization of splicing effects for the c.3226+2T>G, c.3227-1G>A, and the c.3289-2A>G variants

Minigene assays in HEK293T cells showed that none of the three canonical splice variants retain normal splicing, and every product causes a frameshift (Fig. 2A–B). The c.3226+2T>G variant caused complete skipping of exon 10 (r.3139_3226del, p.Ile1047Profs*31). The c.3227-1G>A variant activated a cryptic acceptor that truncates exon 11 to its last 24 bases (r.3227_3264del, p.Ala1076Aspfs*7; ∼87%) or an intronic cryptic acceptor that inserts 11 nucleotides (r.3226_3227insgugcuuggcaa, p.Ala1076Glyfs*35; ∼13%). The c.3289-2A>G variant activated downstream AG acceptors within exon 12, removing the first two (r.3291_3292del, p.Arg1097Serfs*5; ∼57%) or four bases (r.3289_3292del, p.Arg1097Profs*9; ∼29%), or caused skipping of exon 12 (r.3290_3378del, p.Arg1097Ilefs*4; ∼14%). Proportions for these two variants are from TOPO clones (n=15 for c.3227-1G>A and n=14 for c.3289-2A>G, Fig. 2B).

**Figure 2.**
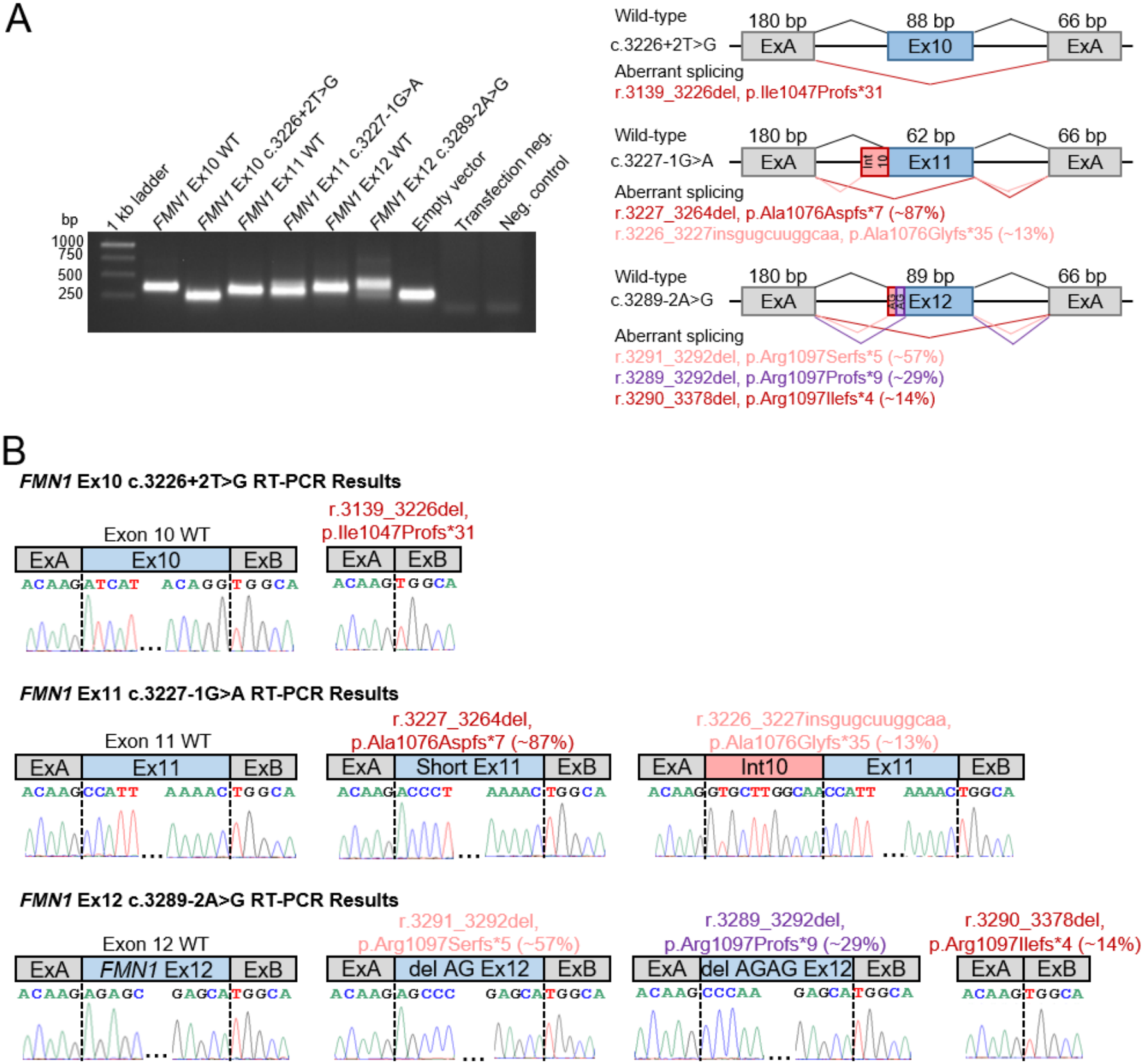
RNA functional studies of the *FMN1* c.3226+2T>G, c.3227-1G>A and c.3289-2A>G variants. (A) Gel electrophoresis of the RT-PCR of the *FMN1* c.3226+2T>G, c.3227-1G>A, and c.3289-2A>G variants with respective wild-type exons and assay controls (left). Transfection negative and PCR negative controls performed as expected. The splice schematic corresponding to each band size (right). ExA and ExB are pET01 vector exons, and percentages are from TOPO clones. (B) Sanger sequencing of each cDNA exon-exon junction. The *FMN1* Ex10 c.3226+2T>G (upper panel), Ex11 c.3227-1G>A (middle panel), and Ex12 c.3289-2A>G results are shown, with r. and p. position coordinates following the color code from panel A.

### Sensorineural hearing loss in the *Fmn1* Δ5 and *Fmn1* Δ11 mouse models

We generated two alleles in exon 5 of mouse *Fmn1*, a 5 bp deletion (*Fmn1* Δ5) and a 10 bp deletion with an adjacent G>A substitution (*Fmn1* Δ11), each predicted to shift the reading frame (Fig. 3A). Homozygous mutants had elevated auditory brainstem response thresholds relative to heterozygous littermates at 3 weeks, 6 weeks and 5 months (Fig. 3B), approximately 20 to 35 dB SPL higher at mid frequencies and more at 4 and 32 kHz, without clear progression. Scanning electron microscopy at 6 weeks showed intact stereociliary bundles on inner and outer hair cells, but revealed bulging of pillar and Deiters’ cells in mutant mice (Fig. 3C).

**Figure 3.**
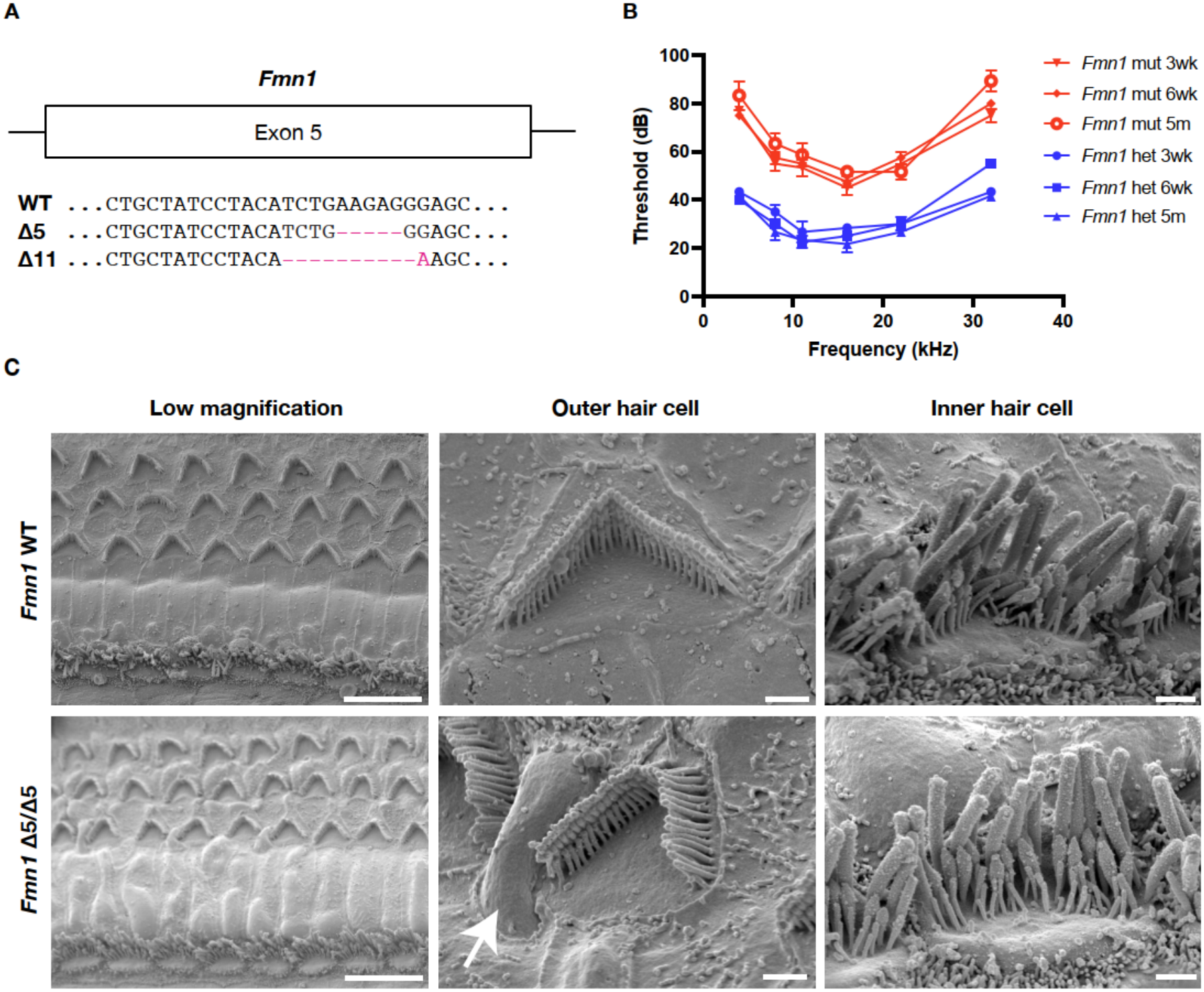
CRISPR/Cas9-induced *Fmn1* mutations cause hearing loss and disrupt cochlear microtubule architecture. (A) Schematics of the mutant alleles identified by nanopore sequencing of genomic DNA from pups generated by delivering *Fmn1*-targeting CRISPR/Cas9 guide RNAs to mouse embryos using the i-GONAD method. (B) Auditory brainstem response (ABR) thresholds at 3 weeks, 6 weeks, and 5 months of age. Homozygous *Fmn1* mutant mice (*Fmn1*Δ*5/*Δ*5* and *Fmn1*Δ*11/*Δ*11*) showed early-onset, moderate-to-severe hearing loss, whereas heterozygous mice maintained thresholds within the normal range. All mice were on an FVB background. At 3 and 6 weeks, the sample sizes were *Fmn1*Δ*5*/+ (n = 3) and *Fmn1*Δ*5/*Δ*5* (n = 3) at each age. At 5 months, sample sizes were *Fmn1*Δ*5*/+ (n = 2), *Fmn1*Δ*11*/+ (n = 1), *Fmn1*Δ*5/*Δ*5* (n = 2), and *Fmn1*Δ*11/*Δ*11* (n = 1). Data are shown as mean ± SEM after pooling across variants within zygosity. (C) Scanning electron micrographs showing cochlear microtubule architecture in 6-week-old WT and *Fmn1*Δ*5/*Δ*5* mice. Representative images are shown from three mice per genotype. Arrow indicates a bulging support cell head in the mutant. Scale bars: 10 µm in low magnification images and 1 µm in the outer hair cell and inner hair cell views.

## Discussion

Recent advances in the identification of hearing loss-associated genes have been enabled by several approaches. Firstly, the study of consanguineous families, in which rare homozygous alleles are enriched, has contributed to the identification of over 90% of autosomal recessive genes (16). Secondly, is the fruitful exchange between human and mouse genetics, in which patient-derived candidate variants are tested for a concordant hearing loss phenotype in an animal model. Conversely, genes first identified in mouse strains with hearing loss may become candidates for human screening (17, 18). Finally, linked genotype and phenotype data from very large case collections now enable the statistical identification of genes in which rare variants are enriched among unrelated people with hearing loss (13). Candidate genes identified by virtue of a statistical association with a phenotype in a single case collection remain conjectural until the identification of additional families corroborating the association and support from experimental models. This illustrates the importance of multidisciplinary approaches to candidate gene identification and of data sharing across collaborative international networks to confirm associations and extend disease descriptions (19).

*FMN1* was one such candidate, initially characterized through recessive mouse limb deformity phenotypes and subsequently shown to play a direct role in limb development, with its disruption causing oligodactyly and altered BMP signalling (15, 20). Formins are large multidomain proteins that regulate cytoskeletal organization through their FH1 and FH2 domains, which promote actin nucleation and elongation; several family members also interact with microtubules (21). We and others previously showed that dominant gain-of-function variants in the formin gene *DIAPH1* cause autosomal dominant hearing loss with or without macrothrombocytopenia (22, 23). These variants constitutively activate DIAPH1 by disrupting its autoinhibitory mechanism, leading to aberrant F-actin elongation and abnormally stable, rigid microtubules. Hearing loss was subsequently linked to defects in hair cell stereocilia (24). Variants in other formin genes cause autosomal dominant human disease in several organ systems, including auditory neuropathy (*DIAPH3*) (25), glomerular disease and neuropathy (*INF2*) (26), and cardiomyopathy (*FHOD3*) (27).

Our findings establish biallelic *FMN1* loss-of-function as a cause of autosomal recessive non-syndromic hearing loss. Six families with five distinct alleles, all predicted to truncate or disrupt splicing, are consistent with the previous single-family report (14). Hearing loss was the only feature shared by all affected individuals, and none had the limb anomalies seen in *Fmn1* mutant mice (15). Variable additional findings could mean that a broader or incompletely penetrant phenotype cannot yet be excluded. Some individuals had additional findings: light hair at birth (A3, B3, D23), sparse grey hair (B4), hypopigmented macules (B3, B4) and mild craniofacial features (B3, B4, C4, D23). These were variable within and between families, and two individuals carried other diagnoses (cystic fibrosis in F3 and congenital hypothyroidism in C4). Given the high proportion of consanguineous families (five of six) and that all affected individuals were homozygous, including those from the family without reported parental relatedness, the additional findings may reflect other recessive variants within shared regions of homozygosity rather than *FMN1* loss-of-function, as illustrated by the second molecular diagnoses in F3. Furthermore, the previous single-family report noted silvery-grey hair and mildly lighter skin in affected individuals from a consanguineous family, which the authors attributed to a different mechanism (14). We, therefore, regard these findings as unlikely to be core features and consider the phenotype predominantly non-syndromic, while recognizing that a modest effect of *FMN1* on pigmentation or craniofacial development cannot be excluded in a cohort of this size. These features merit attention in future cases. Pigmentation could not be assessed in our mouse models.

The alleles in the six families lie downstream of the coiled-coil region that harbours the earlier splice variant and converge on loss of the FH2 domain, which nucleates actin; whether they act through nonsense-mediated decay or a truncated protein remains to be determined. The three splice-site variants were tested in minigene assays, in which none retained normal splicing and all products shifted the reading frame. This is a heterologous system in HEK293T cells, and the relative abundance of transcripts, estimated from 14 to 15 cloned amplicons per variant, should be regarded as semi-quantitative. Patient-derived RNA was not available to confirm these outcomes.

The conserved FH2 domain shared by DIAPH1 and FMN1 regulates actin nucleation and filament elongation and has also been implicated in microtubule stability (28). Interestingly, deafness-associated gain-of-function variants in *DIAPH1* and the reported *FMN1* nonsense variants may retain the FH2 domain, raising the possibility that the functional consequences of these variants depend on whether the domain remains intact and functional.

Two independent frameshift alleles in *Fmn1* reproduce the hearing loss phenotype, which argues against an allele-specific or background effect in the recently published line. The preservation of stereocilia bundles at 6 weeks, together with bulging of pillar and Deiters’ cells, is consistent with the hair cell sparing previously reported and points to the supporting cell microtubule network, not the mechanotransduction apparatus, as the likely site of dysfunction (14). Several limitations apply to the mouse data. Numbers were small, the two alleles were pooled by zygosity at 5 months, and heterozygous littermates served as the comparator. Our mice were generated on the albino FVB/NJ background, which precluded assessment of pigmentation and, therefore, of the pigmentary findings in some affected individuals.

Clinically, *FMN1* should be considered in congenital non-syndromic sensorineural hearing loss, and the evidence here is suitable for gene-disease validity curation. Remaining questions concern the effect of these alleles on transcript and protein in cochlear and patient-derived tissue, and the cellular basis of supporting-cell dysfunction, which will require further studies of the microtubule network in the organ of Corti.

## Materials and Methods

### Patient recruitment and consent

The study cases and family members were identified through local otolaryngology or clinical genetics services at collaborating hospitals and underwent diagnostic or research genetic testing at regional or national genome sequencing providers. Participants identified in the UK National Genomics Research Library (NGRL) (pedigrees A and C) were enrolled to the library under a protocol approved by the East of England and Cambridge Central Research Ethics Committee (ref. 20/EE/0035) (29). We obtained written informed consent to publish additional clinical data from a subset of the affected cases in the NGRL following local best practices. Enrollment to the NGRL required participants to consent for storage and analysis of anonymized phenotype and genotype data. We obtained additional consent to publish relevant clinical data not deposited in the NGRL in accordance with best research practice at collaborating UK National Health Service hospitals. Genome sequencing was performed by Genomics England as previously reported (13).

For families identified outside of the UK, this study was approved by the institutional review boards of University Medical Center Göttingen (22/6/26), Boston Children’s Hospital (IRB P-00031494), and Mashhad University of Medical Sciences (IR.MUMS.MEDICAL.REC.1402.090) as relevant for each collaborating institution. Consent was obtained from all affected cases and relevant family members or from the parents of minor children. For the PFMG family (pedigree B), genome sequencing was performed as part of standard clinical care in compliance with the French law on bioethics (2004-800, 06/08/2004). Patients had signed written informed consent forms for clinical practice and had been informed of the research use of what remained of their samples after establishing the molecular diagnosis. For pedigrees B, D, and F genome sequencing was performed on the affected cases only. For pedigree E, parent-child trio exome sequencing was performed following a negative hearing loss gene panel diagnostic testing. Variants were annotated against the canonical *FMN1* transcript NM_001277313.2 and GRCh38 and were filtered against gnomAD v4.1.2. Splice site variants were assessed with SpliceSiteFinder-like, MaxEntScan, NNSPLICE and GeneSplicer in Alamut Visual Plus (SOPHiA Genetics, Saint-Sulpice, Switzerland), as previously described (30), and with SpliceAI (31).

### Determination of hearing loss severity

Hearing loss severity was determined using the pure-tone average from 0.5 kHz to 4 kHz of the better ear and was determined to be mild with averages between 20-40 dB hearing level, moderate from 41-70 dB hearing level, and severe between 71-95 dB hearing level.

### Minigene analysis of splice site variants

Minigene assays to assess the effects of the splice site variants in the cases from pedigrees C, D, and E followed a published pET01 exon-trapping protocol (32) in which polymerase chain reaction (PCR) amplicons were generated from genomic DNA samples from healthy control DNA that corresponded to the *FMN1* regions 10, 11, and 12, respectively. After cloning into a pET01 vector, site directed mutagenesis was used to introduce the c.3226+2T>G, c.3227-1G>A and c.3289-2A>G variants observed in the cases. After transfection of the mutated and control reference constructs into HEK293T cells, the effects of the variants on *FMN1* mRNA was investigated by RT-PCR and Sanger sequencing. For the c.3227-1G>A and c.3289-2A>G variants, additional TOPO cloning was performed (32). Full experimental details of the minigene experiments is described in Supporting Information.

### Mouse *Fmn1* inactivation model

Mouse alleles were generated using the i-GONAD method (33, 34). Auditory brainstem response testing and scanning electron microscopy were performed according to the described protocols. All animal experiments were reviewed and approved by the Indiana University Indianapolis Institutional Animal Care and Use Committee.

### Mouse model generation and characterization

Two mouse lines were generated with different inactivating deletion variants in *Fmn1*, the murine ortholog of *FMN1*. The deletions involved *Fmn1* exons 5 (Δ5 strain) or 11 (Δ11 strain). The resulting variants were a 5 bp deletion (hereafter called Δ5) or a 10 bp deletion and a G>A deletion (called Δ11). Deletions were introduced to FVB/NJ embryos by CRISPR-Cas9 via the i-GONAD method previously described (33, 35, 36).

Auditory brainstem response (ABR) waveforms for mice were collected using a Tucker Davis Technologies System 3 at frequencies of 4, 8, 11, 16, 22, and 32 kHz as described previously (37). Scalp potentials were recorded using subdermal electrodes following anesthetization with Avertin. Waveforms for each frequency were collected starting at 90 dB, decreasing in 5-dB steps to a subthreshold level. The collected waveforms were stacked, and the lowest level of stimulation that resulted in a definite waveform was considered to be the threshold.

In order to study inner ear ultrastructure, dissected cochleae were fixed in 2.5% glutaraldehyde, 0.1 M sodium cacodylate, 2 mM CaCl_2_ for 2 h at 25°C and then decalcified in 170 mM EDTA in PBS for 16 h at 22°C. The dissected organ of Corti was incubated in 2% each of arginine, glutamine, glycine, and sucrose in water overnight at 25°C, followed by incubation in 2% tannic acid and guanidine hydrochloride for 2 h at 25°C, with extensive water washes between steps. The samples were transitioned to 100% ethanol, critical point dried from CO_2_, and sputter-coated with gold. Samples were imaged using a JEOL JSM-7800F field emission scanning electron microscope.

Detailed description of experimental protocols for *Fmn1* targeting functional and ultrastructural cochlear evaluation are documented in supplementary information.

## Data Availability

All data produced in the present study are available upon reasonable request to the authors.

## Data Availability

Data from the NGRL used in this research are available within the secure Genomics England Research Environment. Access to NGRL data is restricted to adhere to consent requirements and protect participant privacy. Data used in this research include genotypes in *FMN1* and phenotype information on affected individuals. Access to NGRL data is provided to approved researchers who are members of the Genomics England Research Network, subject to institutional access agreements and research project approval under participant-led governance. For more information on data access, visit: https://www.genomicsengland.co.uk/research. *FMN1* variants have been submitted to ClinVar under accession SUB16594439.

## Ethical Approval

The ethics committees of the East of England and Cambridge Central Research Ethics Committee (ref. 20/EE/0035), the Plan France Medecine Genomique (PFMG 2004-800 06/08/2004), the University Medical Center Goettingen (22/6/26), Boston Childrens Hospital (IRB P-00031494), and Mashhad University of Medical Sciences (IR.MUMS.MEDICAL.REC.1402.090) gave ethical approval for this work.

## Acknowledgments

We thank the families for their participation. We gratefully acknowledge the participants of the NGRL, whose contributions made this research possible. Secure access to the NGRL under project ID RR660 was provided by Genomics England, which delivers the NGRL in partnership with NHS England, and is wholly owned by the UK Department of Health and Social Care. The NGRL contains participants’ health data collected by the NHS as part of their care, along with samples and data from their participation in research, for which fully informed consent has been obtained. This includes genomic and clinical data provided through the NHS Genomic Medicine Service, as well as data obtained through research studies, including the 100-KGP and the Generation Study, both of which are delivered in partnership with the NHS, and from other research cohorts involving external collaborators. The Wellcome Trust, Cancer Research UK and the Medical Research Council have also funded research infrastructure. This study was further made possible through access to the data generated by the 2025 French Genomic Medicine Initiative. This study was funded by the German Research Foundation (DFG) Heisenberg program VO 2138/8-1 grant 543719215, and the DFG Collaborative Research Center 1690 “Disease Mechanisms and Functional Restoration of Sensory and Motor Systems” (Project A03). We thank Sabine Buth for the excellent technical support.

