## Supplementary information for "Biallelic loss-of-function variants in *FMN1* cause recessive hearing loss in humans and mice"

*Ernest Turro

**Email:** ernest.turro@mssm.edu

**This PDF file includes:**

Supporting text

Table S1

Supporting Information Text

**Minigene assay for *FMN1* splice site variants.** Genomic DNA from a subjectively normal hearing control individual was amplified using standard cycling conditions. Primers were designed with added restriction sites. The following exons were amplified with flanking intronic sequence: exon 10 (F: 5-aattctcgagGATTGGAGGCTATGAAGTGACT-3´ and R: 5-attggatccGGAAGGATAATGGCACTGGG-3´), exon 11 (F: 5-aattctcgagTGGTAATGGGCAAGAGTCAGT-3´ and R: 5´-attggatccCTTCATTCACTTGGCCAGCA-3´), and exon 12 (F: 5´-aattctcgagTTCTTGTGTCTAGGGTGGGC-3´ and R: 5´-attggatccAGTTACACCCCGGAGTTCTG-3´). Amplified and digested amplicons were ligated into the pET01 vector and transformed into NEB 5-alpha (New England Biolabs). Site-directed mutagenesis was performed with primers designed using NEBaseChanger v2.11.0 (c.3226+2T>G F: 5´-TCCAACAGGGgAAGTCTTTTC-3´ and R: 5´-TATCCTTCATTTCTAAATGTAAACTAGATATC-3´; c.3227-1G>A F: 5´-GTGCTTGGCAaCCATTTTCAA-3´ and R: 5´-CCAAAAAGAAAAGAGGATAAGGG-3’; c.3289-2A>G F: 5´-ATTTTGATACgGAGAGCCCAAG-3´ and R: 5´-AGAAAACAAAACCAAAAAAAAAAAAAAAAAAAAG-3’) to generate targeted variants. Wild-type and variant clones were confirmed by Sanger sequencing. HEK293T cells (ATCC) seeded at 2 × 10⁵ cells/mL were transfected with 1 µg of each construct using FuGENE 6 (Promega), with empty-vector and no-transfection controls, and harvested after 48 h. Total RNA (miRNeasy Mini Kit, Qiagen) was reverse transcribed (High-Capacity RNA-to-cDNA Kit, Applied Biosystems), and cDNA was amplified with vector-specific primers (F: 5´-GATGGATCCGCTTCCTGCCCC-3’ and R: 5´-CTCCCGGGCCACCTCCAGTGCC-3’) and separated by agarose gel electrophoresis and analyzed by Sanger sequencing. TOPO cloning with the Zero Blunt TOPO PCR Cloning Kit (Thermo Fisher Scientific) was performed for the c.3227-1G>A and c.3289-2A>G variants to resolve Sanger sequencing traces.

***Fmn1* mutant mouse line generation.** Primers and guide RNAs were customized and purchased from IDT. Based on Build 38 in UCSC Genome Browser crosschecked with ENSEMBL. The *Fmn1* mutant mouse lines were generated with guide RNA (gRNA) targeting exon 5 of *Fmn1* (NM_010230.2) made by mixing crRNA (Integrated DNA Technologies, IDT, 5’-/AltR1/rCrUrGrCrUrArUrCrCrUrArCrArUrCrUrGrArArGrGrUrUrUrUrArGrArGrCrUrArUrGrCrU/AltR2/−3’) and tracrRNA (IDT) at 100 μM in duplex buffer (IDT), heating to 94 °C for 5 min, and cooling to room temperature. To assemble the ribonucleoprotein (RNP) complex, 2.25 μl gRNA and 0.75 μl recombinant *S. pyogenes* Cas9 endonuclease (IDT) were mixed in 4.5 μl OPTI-MEM medium (Gibco) and incubated at room temperature for 20 min. Fast Green (1 μl of a 1% filtered solution, Thermo Fisher Scientific) was added to aid visualization. Female mice with copulation plugs, estimated to be 14-16 h post mating, were anesthetized with isoflurane. The oviducts were exposed by an incision on the back of the mice. Each side of oviduct was injected with the RNP complex solution via a glass micropipette glass needle. The oviducts were electroporated with square wave pulses (8 pulses, duration 5 ms, interval 1 s, field intensity 50 V) delivered using tweezertrodes (BTX) connected to an ECM830 electroporator (BTX). The oviducts were repositioned, and the incision was closed with surgical staples. The resulting pups were genotyped by amplifying the targeted regions by polymerase chain reaction (PCR) using primers from genomic DNA isolated from tail snips. *Fmn1* Δ5 genotyping primers were F/R 5’-CTAGAAAGGGCCCAGCATTAG-3’/ 5’-TCTTCTTTGTGCTCCCTCTT-3’ and F/R 5’-GCTATCCTACATCTGGGAGC-3’/ 5’- GTAGAAGCCTCAATACTCTGTCTTC-3’. *Fmn1* Δ11 genotyping primers were: F/R 5’- CTAGAAAGGGCCCAGCATTAG-3’/5’-CTTTGTGCTCCCTCTTCAGAT-3’ and F/R 5’- CTAGAAAGGGCCCAGCATTAG-3’/ 5’- CGATTTCTTCTTTGTGCTTTGT-3’. PCR products were purified using ReliaPrep DNA Clean-up and Concentration System (Promega, Cat. # A2892) and sequenced by an amplicon sequencing service from Plasmidsaurus Inc. The mutations on each pup were identified by aligning the raw sequence reads.

Table

Table S1. Splice predictions of *FMN1* canonical splice variants

| Variant | SpliceSiteFinder-like | MaxEntScan | NNSPLICE | GeneSplicer | SpliceAI 10k  [≥0.2\|0.5\|0.8] | AbSplice  [≥0.01\|0.05\|0.2] |
| --- | --- | --- | --- | --- | --- | --- |
| c.3226+2T>G | -100% | -100% | -100% | NS | 0.842 (AL, 89)  0.998 (DL, 2) | 0.36 |
| c.3227-1G>A | -100% | -100% | NS | -100% | 0.89 (AL, 1) | 0.11 |
| c.3289-2A>G | -100% | -100% | -100% | -100% | 0.89 (AL, -2)  0.39 (AG, -4) | 0.20 |

Abbreviations: AG, acceptor gain; AL, acceptor loss; DL, donor loss, NS, no score
